# How many doses of sulfadoxine-pyrimethamine do pregnant women need? A survey-weighted causal analysis in Ghana and Nigeria with a robust trial-derived prior

**DOI:** 10.64898/2026.11.27.26369127

**Authors:** Godswill Apameh Dongnaan, Emmanuel Segun Oguntade, Rauf Ibrahim Rauf, Chinedu Kingsley Nwankwo

## Abstract

Intermittent preventive treatment of malaria in pregnancy with sulfadoxine-pyrimethamine is given at antenatal visits, and programmes count the women who receive three or more doses. Household surveys routinely show that more doses go with heavier babies, but such comparisons mix the drug with everything else that comes with antenatal care. We used the women’s files of the 2022 Ghana and 2024 Nigeria Demographic and Health Surveys and took each woman’s most recent singleton live birth (Ghana 4,984; Nigeria 13,031). Outcomes were low birth weight (below 2,500 g), birth weight and mother-reported small size at birth. We estimated marginal risks under 0, 1, 2, 3 and 4 or more doses with survey-weighted augmented inverse probability weighting, a model for missing birth weight and a stratified cluster bootstrap. We then combined the survey estimate for three or more versus two doses with a robust hierarchical prior built from a meta-analysis of seven randomised trials (relative risk 0.80; 95% confidence interval 0.69 to 0.94), with an explicit allowance for differences between settings. Coverage of three or more doses was 60.1% in Ghana and 23.2% in Nigeria. In Ghana, crude low birth weight fell from 16.3% with no doses to 5.6% with four or more, but the gradient largely disappeared after adjustment. In Nigeria, women with zero or one dose had more small babies than women with two (relative risk 1.49; 1.29 to 1.75; E-value 2.35). Among Nigerian women who attended antenatal care, three or more doses versus two gave a relative risk of low birth weight of 0.80 (0.45 to 1.55) and 59 g higher birth weight, in line with the trials. Under the robust prior, the posterior probability of benefit was 0.96 in Nigeria and 0.87 in Ghana; in Ghana it fell to 0.70 when the between-setting standard deviation was set at 0.2. Adding a later Nigerian trial to the prior changed these probabilities by about 0.01. In Ghana, 74% of women who stopped at one or two doses had either not been told to take more or not been given the drug. The largest gain lies in moving women from zero or one dose to at least two, mainly through better practice at the antenatal clinic. Survey data alone cannot settle the value of a third dose, but a prior that is explicit about how far trial results travel turns that uncertainty into a statement that clinicians and programme managers can use.

## Introduction

Malaria in pregnancy damages the placenta, slows fetal growth and leaves mothers anaemic. Across most of sub-Saharan Africa, the main protection is a single drug, sulfadoxine-pyrimethamine (SP), given at antenatal care (ANC) visits as intermittent preventive treatment in pregnancy (IPTp). The World Health Organization’s 2012 update asks for a dose at every scheduled visit from the second trimester, at least a month apart, and sets no upper limit [1]. In practice, programmes report the share of women who receive three or more doses (IPTp3+).

Much of the case for a third dose rests on one meta-analysis. Kayentao and colleagues pooled seven trials with 6,281 pregnancies. Compared with two doses, three or more cut low birth weight (LBW) by about a fifth (relative risk [RR] 0.80; 95% confidence interval [CI] 0.69–0.94) and added 56 g to mean birth weight [2]. Those trials ran under different levels of parasite resistance, bed-net use and antenatal practice from what women face today.

Since then, most evidence from routine care has come from household surveys. The usual analysis cross-tabulates doses against LBW and finds a steep gradient. Any clinician can see the catch. The woman who receives four doses booked early, came back often, delivered in a facility and had her baby weighed. The woman with none often did none of these things. So the gradient mixes the drug with the whole package of care, and birth weight is recorded mostly for the women who were better served.

We set out to do two things. First, to estimate what each additional dose does in Ghana and Nigeria, with methods that deal openly with confounding by antenatal care and with the selective recording of birth weight. Second, to show how a prior built from the trials, with an explicit allowance for how far trial results travel, can sharpen an imprecise survey estimate without letting the trials overrule the data. This extends the robust hierarchical prior presented by the first author at the 10th International Conference of the Professional Statisticians’ Society of Nigeria in July 2026 [3]. Ghana and Nigeria make a useful pair: West African neighbours with very different coverage (about 60% versus 23% IPTp3+).

## Materials and methods

### Data and study population

We used the women’s (Individual Recode) files of the Ghana Demographic and Health Survey (DHS) 2022 (GHIR8C) and the Nigeria DHS 2024 (NGIR8B) [4, 5]. Both surveys draw two-stage stratified cluster samples, and we followed the DHS-8 definitions for weights and design variables [6]. Each woman contributed her most recent live birth, restricted to singletons, provided she was asked the IPTp questions. That gave 4,992 births in Ghana and 13,459 in Nigeria, of which 4,984 and 13,031 had a usable dose count.

### Exposure

Doses came from two questions: whether the woman took SP (Fansidar) during the pregnancy (variable M49A) and how many times (ML1). Women who took none were coded 0. We used five levels (0, 1, 2, 3, 4+) for the dose–response analysis and three levels (0–1, 2, *≥*3) for the contrasts that match the trials.

The Nigeria file held impossible counts, up to 90. Values above 6 bunched on multiples of 3, which is what one would expect if some interviewers recorded tablets rather than doses (a dose is three tablets). We divided the multiples of 3 between 9 and 18 by three (132 women) and set the other implausible values to missing (329 women); Table G in S1 Appendix lists every value.

### Outcomes

The primary outcome was LBW, birth weight below 2,500 g from the health card or the mother’s recall (M19). Secondary outcomes were birth weight in grams and small or very small size at birth as reported by the mother (M18). Size at birth was recorded for over 97% of births in both countries and served as a co-primary outcome in Nigeria, where birth weight was missing for 76%. Preterm birth (pregnancy under 9 months, B20) was analysed but treated as unreliable, because Nigeria reported about 1%, far below any clinical estimate.

### Confounders and causal diagram

We chose the adjustment set from a causal diagram of how women reach the antenatal clinic (Fig 1). Model A included maternal age at birth and its square, birth order, education, wealth quintile, region, urban residence, health insurance, marital status, work, whether the pregnancy was wanted, child sex, and a first ANC visit in the first trimester. Model B, the primary model, added the number of ANC visits, iron supplements and deworming. Because these come with SP at the same visits, adjusting for them separates the drug from the rest of the antenatal package. Gestational length lies on the causal path and also limits how many doses a woman can receive, so we did not adjust for it; the term-only analysis addresses it instead.

**Fig 1.**
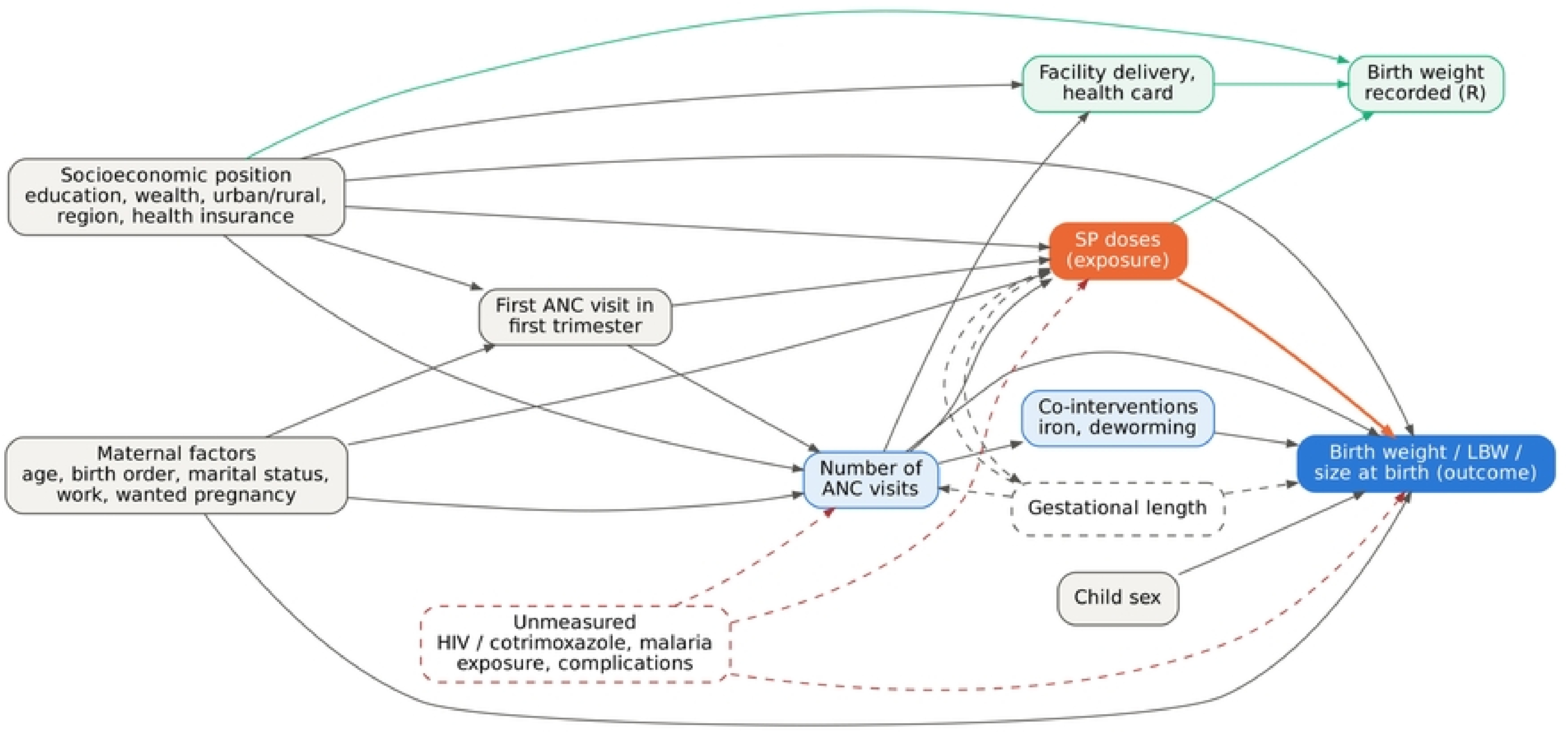
Causal diagram behind the adjustment set. Grey nodes enter both models, blue nodes Model B only, and green nodes only the model for missing birth weight. Dashed nodes are not adjusted for: gestational length is a mediator that also limits the number of doses, and the red dashed node marks unmeasured confounding, assessed with E-values. ANC, antenatal care; LBW, low birth weight; SP, sulfadoxine-pyrimethamine.

Missing timing of the first ANC visit (almost all among women with no visit) was coded as not in the first trimester, and the few missing visit counts (0.3% in Ghana, 2.6% in Nigeria) were set to the median. Births with a missing dose count were excluded.

### Estimation

We used augmented inverse probability weighting (AIPW), a doubly robust estimator that stays consistent if either the treatment model or the outcome model is correct [7, 8], in its form for a treatment with several levels [9]. For dose level *a*, the survey-weighted estimator is

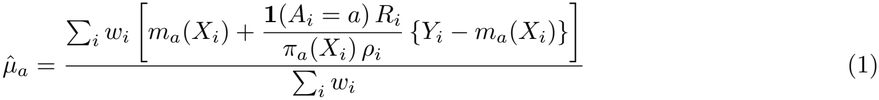

where *w* is the DHS sampling weight, *π* is a multinomial propensity score, *m* is an outcome regression and *R* marks an observed outcome. The term *ρ* is the probability that birth weight was recorded, modelled on the confounders, dose, facility delivery and card availability. Birth weight is therefore treated as missing at random given those factors, not as missing completely at random. Propensity scores were truncated at 0.01. All models were logistic or linear regressions with squared terms for the continuous covariates.

Uncertainty came from 200 bootstrap replicates that resampled clusters within strata with the Rao–Wu rescaling [10], refitting every model each time; we report percentile intervals. Relative risks and differences use two doses as the reference, matching the trials’ comparator. We did not set a significance threshold or correct for multiple comparisons; subgroup analyses are exploratory.

### Robust hierarchical prior

For *θ*, the log RR of LBW for *≥*3 versus 2 doses, the prior was a two-part mixture in the spirit of robust meta-analytic-predictive priors [3, 11]:

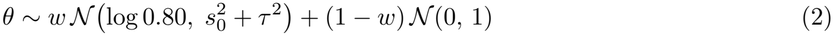

The first part is the trial meta-analysis (*s*_0_ = 0.079 on the log scale) [2]. The term *τ* is the between-setting standard deviation: it widens the prior to reflect how far the earlier trials transport to Ghana and Nigeria today. The second part is a vague component that takes over when the survey clearly disagrees with the trials. The survey estimate enters as a normal likelihood with its bootstrap standard error, and the update is exact: conjugate within each component, with the component weights updated by their marginal likelihoods.

We report results for *w ∈* 1, 0.8, 0.5 and *τ ∈*0, 0.1, 0.2, the posterior probability of any benefit (RR *<* 1) and of a clinically important one (RR *<* 0.9), the posterior weight on the trial component, and a Box prior-predictive p-value for prior–data conflict [12]. The same framework was applied to mean birth weight (trial prior +56 g; 29–83).

To check whether the 2013 prior is out of date, we added the one later randomised comparison of three versus two doses we could extract, an open-label trial of 210 women in Enugu State, Nigeria [13]. It reported LBW in 3.5% versus 12.2% of births. We used the reported risks for the RR and took the log-scale standard error from its adjusted odds-ratio interval (0.04–0.63), since per-arm counts were not available. The updated prior was combined by inverse-variance weighting before *τ* was added.

### Sensitivity analyses

We repeated the analysis in term births only, with card-recorded birth weights only, and in women with at least one ANC visit, the population that could actually have received SP. Effect modification was examined by birth order (first births versus later) and by malaria zone (Ghana’s five northern regions; Nigeria’s North West and North East zones versus the rest). Overlap was checked from the propensity-score distributions (Fig A and Table F in S1 Appendix). E-values were computed for the main relative risks [14].

### Software and reporting

Analyses were done in Python 3.13 with pandas 3.0.5, NumPy 2.5.3, scikit-learn 1.9.1, SciPy 1.18.1 and pyreadstat 1.3.6; figures were drawn with matplotlib 3.11.2 and Graphviz 2.43. The analysis code is provided as S1 Code. The report follows the STROBE guideline for observational studies (S1 Checklist).

### Ethics statement

This is a secondary analysis of de-identified public data. The DHS protocols were approved by the ICF Institutional Review Board and by the national ethics review bodies in Ghana and Nigeria, and respondents gave informed consent before interview, as described in the survey reports [4, 5]. Access to the data was granted by The DHS Program, and the data were accessed for research purposes on 6 October 2026. The files contain no names or addresses, and the authors had no access to information that could identify individual participants during or after data collection. No further ethical approval was needed.

## Results

### Study population

The two countries sit at opposite ends of IPTp delivery (Table 1). In Ghana, six in ten women received three or more doses; in Nigeria, fewer than one in four did, and almost four in ten received none.

**Table 1.** Characteristics of the study population (survey-weighted).

| **Characteristic** | **Ghana 2022 (n = 4,984)** | **Nigeria 2024 (n = 13,031)** |
|---|---|---|
| Mean maternal age at birth (years) | 28.4 | 27.8 |
| First birth (%) | 27.6 | 19.4 |
| Rural residence (%) | 52.3 | 62.0 |
| No formal education (%) | 21.7 | 46.7 |
| Health insurance (%) | 95.1 | 2.5 |
| First ANC visit in first trimester (%) | 64.7 | 25.4 |
| Four or more ANC visits (%) | 88.5 | 52.6 |
| Facility delivery (%) | 85.2 | 41.9 |
| Iron supplements in pregnancy (%) | 92.7 | 65.0 |
| No SP dose (%) | 10.1 | 38.4 |
| Three or more SP doses (%) | 60.1 | 23.2 |
| Birth weight recorded (% of births, unweighted) | 78.6 | 24.0 |
| Low birth weight among those weighed (%) | 8.7 | 6.5 |
| Small or very small at birth (%) | 11.8 | 11.5 |

ANC, antenatal care; SP, sulfadoxine-pyrimethamine.

Nigeria’s lower recorded LBW (6.5%) should not be read as better outcomes: three quarters of babies were never weighed, and those weighed were mostly born in facilities to better-off mothers.

### The crude gradient is mostly confounding

Unadjusted, LBW in Ghana fell steadily with dose: 16.3% (0), 10.1% (1), 8.0% (2), 9.0% (3) and 5.6% (4+). Women with more doses also booked earlier (53% versus 75% in the first trimester for 0 versus 4+ doses), delivered in facilities more often (73% versus 92%), and had birth weight recorded more often (missing for 36% versus 13%). After adjustment the gradient largely went away (Fig 2).

**Fig 2.**
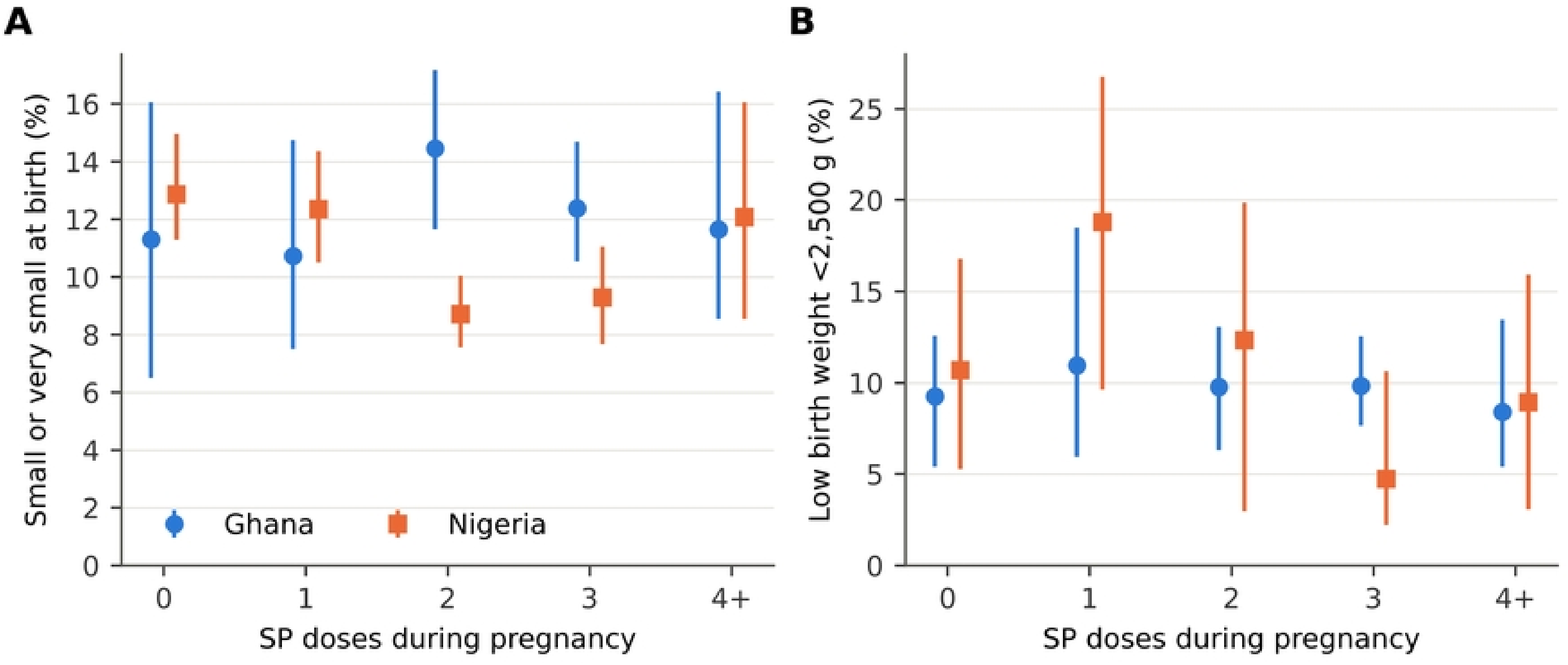
Adjusted risk of small size at birth and low birth weight by number of SP doses, Ghana 2022 and Nigeria 2024. (A) Small or very small at birth. (B) Low birth weight. Points are survey-weighted AIPW marginal risks from Model B with 95% cluster-bootstrap intervals. AIPW, augmented inverse probability weighting; SP, sulfadoxine-pyrimethamine.

### Too few doses: the clearest signal

In Nigeria, stopping at zero or one dose was linked to more small babies, and the result held in every sensitivity analysis. Table 2 gives the main contrasts against two doses.

**Table 2.** Effect of 0–1 and *≥*3 doses versus 2 doses (Model B).

| **Country and population** | **Outcome** | **0–1 vs 2 doses** | **≥3 vs 2 doses** |
|---|---|---|---|
| Nigeria, all births | Small at birth, RR | 1.49 (1.29–1.75) | 1.14 (0.90–1.45) |
| Nigeria, ANC attenders | Small at birth, RR | 1.41 (1.20–1.67) | 1.03 (0.82–1.27) |
| Nigeria, ANC attenders | LBW, RR | 2.23 (1.22–3.71) | 0.80 (0.45–1.55) |
| Nigeria, ANC attenders | Birth weight, g | −49 (−158 to 44) | +59 (−39 to 135) |
| Ghana, all births | Small at birth, RR | 0.71 (0.51–0.93) | 0.85 (0.63–1.11) |
| Ghana, ANC attenders | LBW, RR | 1.02 (0.71–1.70) | 1.03 (0.74–1.51) |
| Ghana, ANC attenders | Birth weight, g | +13 (−111 to 129) | +15 (−87 to 118) |

Survey-weighted AIPW estimates with 95% cluster-bootstrap intervals. ANC attenders: women with at least one antenatal visit. AIPW, augmented inverse probability weighting; ANC, antenatal care; LBW, low birth weight; RR, relative risk.

For Nigeria’s small-at-birth result (RR 1.49), an unmeasured confounder would need a risk ratio of 2.35 with both dose and outcome to explain it away, and 1.89 to move the interval to include 1. Ghana runs the other way: women with 0–1 doses had fewer small babies than women with two. This group is small (22% of births) and probably mixes women who started antenatal care late with women advised not to take SP, such as those on cotrimoxazole; we return to this in the Discussion.

### A third dose: what the trials add

On its own, neither survey can say whether a third dose helps (Fig 3, top row). Nigeria’s point estimate, RR 0.80, is the trial estimate exactly, but its interval runs from 0.43 to 1.46. Ghana’s is centred on no effect (Table 3).

**Table 3.**
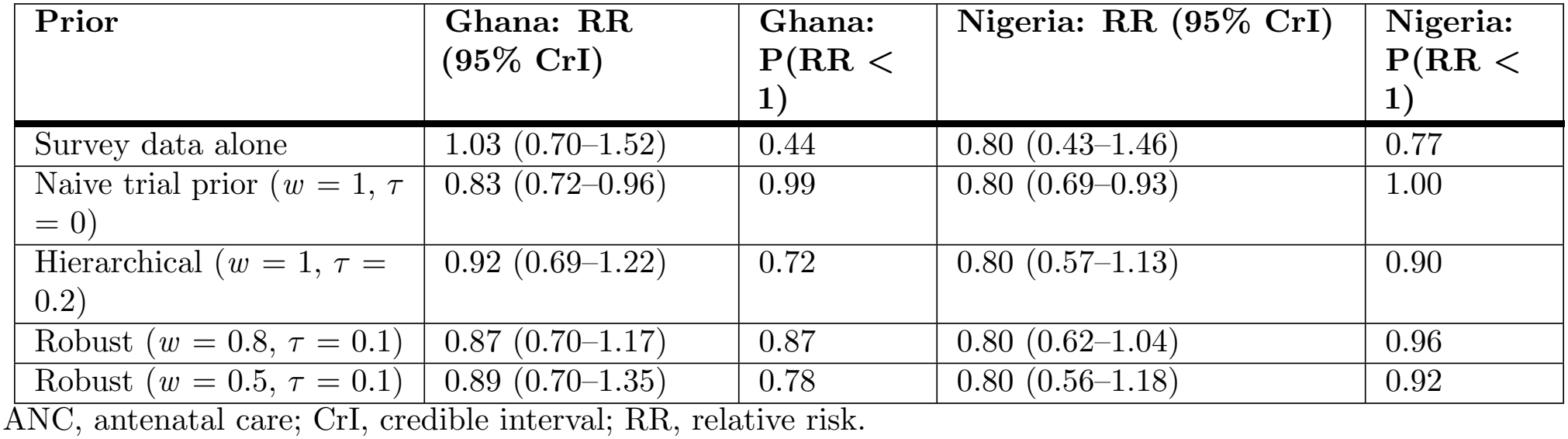
Bayesian synthesis for low birth weight, *≥*3 versus 2 doses (women with at least one ANC visit).

| **Prior** | **Ghana: RR (95% CrI)** | **Ghana: P(RR < 1)** | **Nigeria: RR (95% CrI)** | **Nigeria: P(RR < 1)** |
|---|---|---|---|---|
| Survey data alone | 1.03 (0.70–1.52) | 0.44 | 0.80 (0.43–1.46) | 0.77 |
| Naive trial prior (*w* = 1, *τ* = 0) | 0.83 (0.72–0.96) | 0.99 | 0.80 (0.69–0.93) | 1.00 |
| Hierarchical (*w* = 1, *τ* = 0.2) | 0.92 (0.69–1.22) | 0.72 | 0.80 (0.57–1.13) | 0.90 |
| Robust (*w* = 0.8, *τ* = 0.1) | 0.87 (0.70–1.17) | 0.87 | 0.80 (0.62–1.04) | 0.96 |
| Robust (*w* = 0.5, *τ* = 0.1) | 0.89 (0.70–1.35) | 0.78 | 0.80 (0.56–1.18) | 0.92 |

ANC, antenatal care; CrI, credible interval; RR, relative risk.

**Fig 3.**
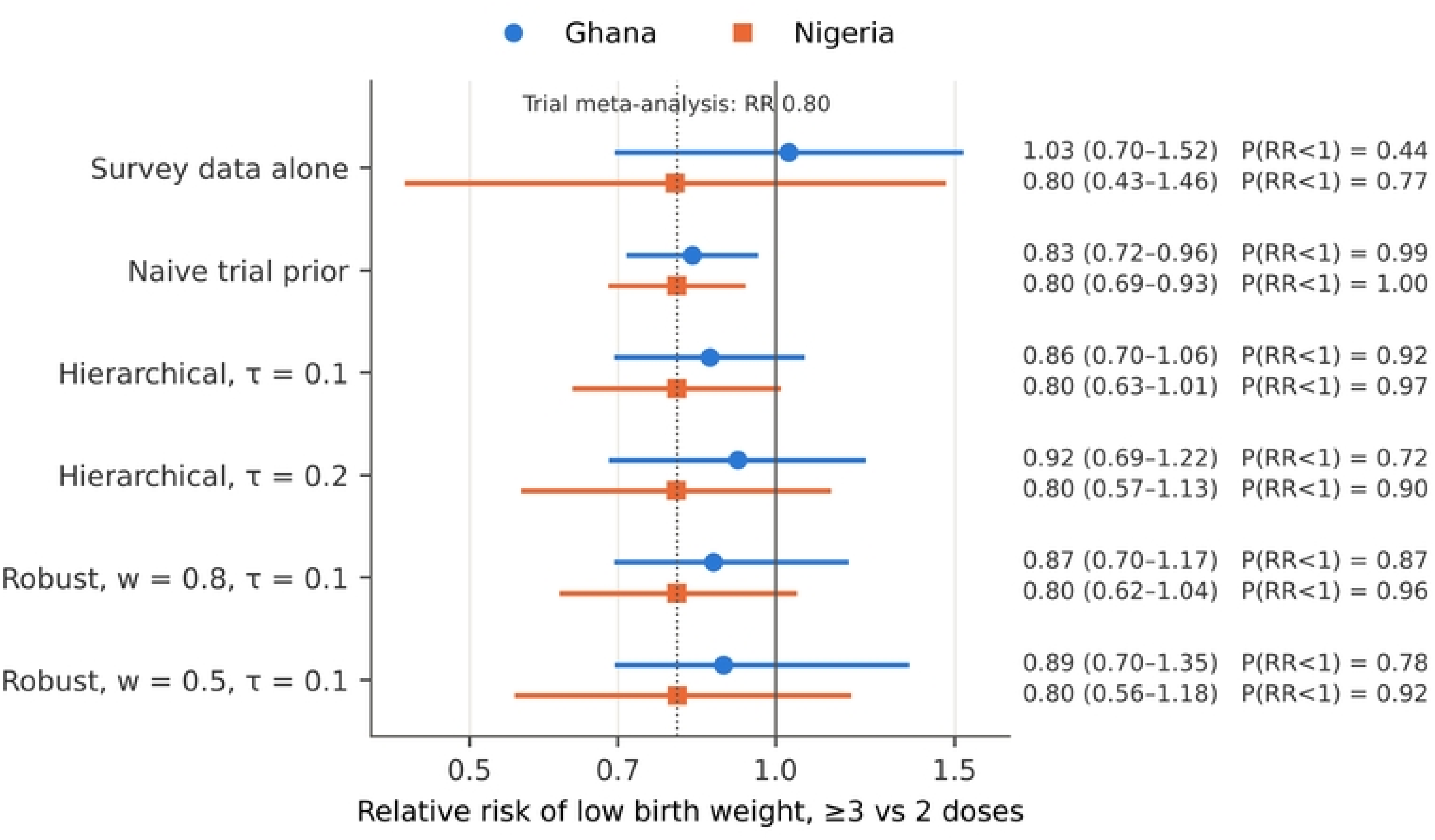
Posterior relative risk of low birth weight, *≥*3 versus 2 doses, under different priors. Women with at least one antenatal visit. Points are posterior medians with 95% credible intervals; the dotted line marks the trial meta-analysis (RR 0.80). *w*, prior weight on the trial component; *τ* , between-setting standard deviation on the log RR scale; RR, relative risk.

There was no prior–data conflict in either country (Box p = 0.24–0.39 in Ghana and 0.99 in Nigeria), and the trial component kept 90–93% of its weight under the robust prior. For birth weight, the robust prior gave +51 g (4 to 85) in Ghana and +56 g (23 to 90) in Nigeria.

Adding the 2018 Enugu trial moved the trial prior from RR 0.80 (0.69–0.94) to 0.79 (0.68–0.92), with no evidence of heterogeneity between the two sources (Q = 2.1, p = 0.15). The posteriors barely changed: under the robust prior (*w* = 0.8, *τ* = 0.1), the probability of benefit was 0.88 in Ghana and 0.96 in Nigeria, against 0.87 and 0.96 with the original prior.

The Nigerian conclusion barely moves across priors. The Ghanaian one does: the probability that a third dose helps runs from 0.99 under the naive prior to 0.72 once trial effects are allowed to vary by setting with *τ* = 0.2. Fig 4 shows why the robust prior is safe to use: when a survey disagrees strongly with the trials, the posterior follows the survey instead of being pulled towards RR 0.80.

**Fig 4.**
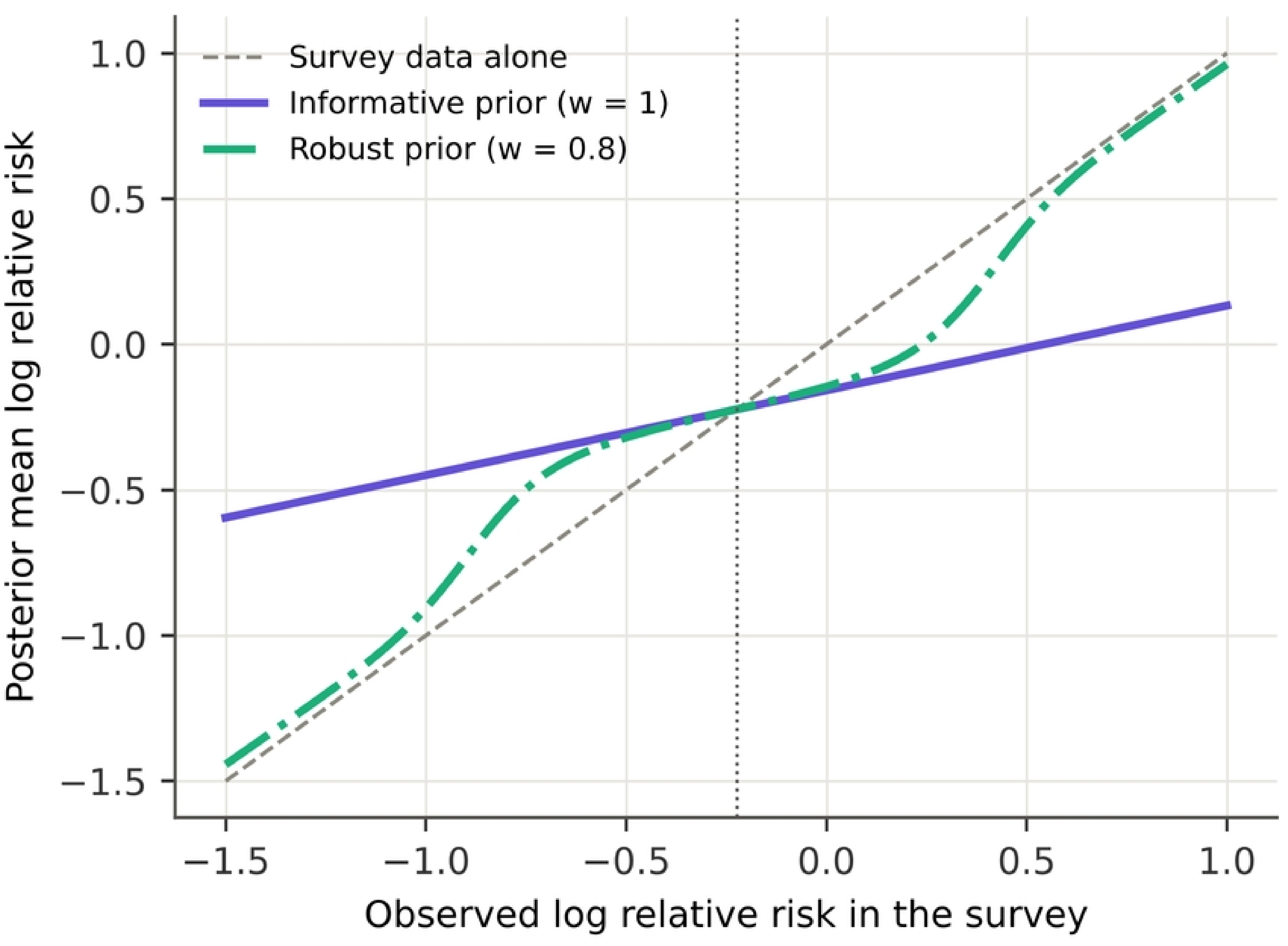
Posterior mean against the observed survey estimate under informative and robust priors. Operating characteristic computed at Ghana’s standard error (0.20) with *τ* = 0.1. The dotted line marks the trial estimate, log 0.80. *w*, prior weight on the trial component.

### Why women stopped early in Ghana

Ghana asked women with one or two doses why they did not take more. Most answers point to the clinic, not the woman (Table 4).

**Table 4.** Reasons for taking only one or two SP doses, Ghana 2022.

| **Reason (more than one allowed)** | **% of women with 1–2 doses (n = 1,463)** |
|---|---|
| Not aware more doses were needed | 40.5 |
| Not given by the provider | 33.3 |
| Side effects | 8.4 |
| Did not want to take it | 5.8 |
| No money | 3.3 |
| Facility too far | 3.1 |
| Drug not available | 1.7 |

Survey-weighted percentages. SP, sulfadoxine-pyrimethamine.

### Subgroups and sensitivity analyses

Restricting to term births, or to card-recorded birth weights, did not change the conclusions: no contrast in the five-level LBW models reached conventional precision in either country (Tables C and D in S1 Appendix). In Ghana, term-only estimates moved slightly towards benefit (3 versus 2 doses, RR 0.85; 0.56–1.47).

Subgroup estimates by birth order and malaria zone were too imprecise to interpret, and some rested on very low baseline risks (preterm birth among Ghanaian multigravidae, 0.9%). They are in Table E in S1 Appendix, and we draw no conclusions from them. We do not interpret Nigeria’s 4+ estimate. Few women were predicted to reach four doses (median propensity 0.09, and 4.9% of recipients below 0.02; Table F in S1 Appendix), and the group includes the recoded tablet counts.

## Discussion

The most useful result for practice is the simplest: in Nigeria, women who received zero or one dose had about 40–50% more small babies than women who received two. That finding survived adjustment for the whole antenatal package, restriction to antenatal attenders, and a sizeable E-value. For a country where 38% of women get no SP at all, closing that gap matters more than arguing about a fourth or fifth dose.

The value of a third dose is harder to pin down from surveys, and we think it is honest to say so. In Nigeria, the survey and the trials agree almost to the decimal (RR 0.80), and combining them gives a posterior probability of benefit above 0.85 under every prior we tried. In Ghana, the survey points to no effect. Several things could explain this. Ghana’s women already receive much more antenatal care and iron, which may leave less room for SP to make a difference. Women also recall the number of doses up to two years later, and random misclassification of dose pulls estimates towards the null. And confounding by indication may persist: women with complications return to the clinic more often and so receive more doses.

The Ghanaian 0–1 dose group deserves a second look. Its lower risk of small babies runs against biology and against the Nigerian data. HIV-positive women taking cotrimoxazole are advised not to take SP [1], and women who book late or attend a single visit are not a random group. The survey does not let us separate these, which is one reason we anchored the trial comparison at two doses rather than zero.

### What the prior adds

A trial-derived prior is not there to make the survey repeat the trials. Its job is to state, in numbers, how much we are willing to borrow. Under a naive prior, Ghana’s posterior probability of benefit is 0.99, almost entirely because of the trials. Once we allow trial effects to vary between settings (*τ* = 0.2, meaning a typical setting’s RR could plausibly lie anywhere from about 0.55 to 1.2), it drops to 0.72. A reader can choose their own *τ* and read off the answer. The robust mixture adds a second safeguard: had the surveys clearly contradicted the trials, the posterior would have followed the surveys (Fig 4). Neither country triggered that, so the trials were borrowed fully but not blindly.

This matters beyond malaria. Survey-based estimates of intervention effects are common in African health research and usually too imprecise to guide decisions on their own. A transparent, conflict-aware prior from existing trials is a practical way to use both sources without hiding the assumptions.

### Strengths and limitations

The analysis used the newest nationally representative data from both countries, a doubly robust estimator that also corrects for selective recording of birth weight, and design-based uncertainty. Its main weaknesses are those of any cross-sectional survey. Dose counts are self-reported, and in Nigeria some interviewers evidently recorded tablets. Birth weight is missing for most Nigerian babies, and our correction assumes it is missing at random given facility delivery, card availability and the confounders. Gestational age is reported in whole months and preterm birth is clearly under-reported, so we could not separate growth restriction from early delivery. We had no measure of HIV status, placental malaria, parasite resistance markers or bed-net use during the pregnancy itself. Finally, the trial prior rests mainly on one 2013 meta-analysis; adding the one later trial we could extract changed nothing material, and newer trials should be added as they appear.

### Implications

For programmes, the Ghanaian reasons for stopping early are striking. Three in four women who stopped at one or two doses were either never told to come back for more or were not given the drug at the visit. Cost, distance and stock-outs together explained fewer than one in ten. These are fixable problems: directly observed dosing at every visit from 13 weeks, a simple dose tracker on the antenatal card, and refresher training for midwives. In Nigeria, the first task is getting women to antenatal care early enough to receive two doses at all.

### Conclusions

Moving women from zero or one dose of SP to at least two is where the clearest benefit lies, and most missed doses are lost inside the clinic. Whether a third dose adds more cannot be settled from surveys alone; a robust, transportability-aware prior built from the trials makes that judgement explicit and shows how much the answer depends on it.

## Data Availability

No data were generated by this study. The following existing data sources were used: the Ghana Demographic and Health Survey 2022 individual recode file (GHIR8C) and the Nigeria Demographic and Health Survey 2024 individual recode file (NGIR8B), both from The DHS Program, available free of charge to registered users via https://dhsprogram.com/data/. The authors had no special access privileges. All analysis code is provided as Supporting Information (S1 Code).

## Supporting information

**S1 Appendix. Supplementary tables and figure**. Table A, Model A results by five dose levels. Table B, Model B results by five dose levels, all outcomes. Table C, term births only. Table D, card-recorded birth weight only. Table E, effect modification by birth order and malaria zone. Table F, propensity-score overlap. Table G, implausible dose counts in the Nigeria file and their handling. Fig A, propensity-score overlap by dose level.

**S1 Checklist. STROBE checklist**. Location of each STROBE item in the manuscript.

**S1 Code. Analysis code**. Python scripts that build the analysis cohort, fit the survey-weighted AIPW models with the cluster bootstrap, and compute the robust hierarchical prior, with a README giving the run order.

## Acknowledgments

We thank The DHS Program and ICF for access to the data, and the women and survey teams in Ghana and Nigeria who made the surveys possible.

